# Comparison of Remote vs. Integrated Camera Video Head Impulse Test (VHIT) Systems with Simultaneous Recordings in Healthy Adults

**DOI:** 10.64898/2026.12.02.26369283

**Authors:** Koray Koçoğlu, Grégory Gérenton, Hung Thai-Van, Sidney I. Wiener, Sylvette R. Wiener-Vacher

## Abstract

**Objectives:** Compare the performance and reliability of a remote-video and a goggles-based video head impulse test system.

**Design:** Individual vestibulo-ocular responses (VOR) to head impulses from ICS Otometrics® (goggles with integrated infrared camera and accelerometer) and Synapsys Inventis® (with a remote camera) recorded simultaneously from the same head impulses and, as a control, separately, were compared in healthy adults.

**Results:** Gain values of individual responses of the two systems to the same head impulses were significantly correlated. In 90% of artifact-free traces, the VOR gain values were within the normal range for averages from multiple impulses (≥.80). These data do not replicate a previous report of unstable traces and erroneous gains with the remote-video system (after signal reprocessing) but are consistent with another report showing normal responses. In simultaneous recordings, remote-camera median peak head and eye velocities were 21% and 18% lower than the goggles-based system while yielding normal VOR gains. In artifact-free data, the goggles-based system (with monocular eye recordings) had significantly lower gains for abduction responses than binocularly recording remote-video system.

**Conclusions:** Gains from individual head impulses of the two systems are correlated and mostly in the normal range. Gains of abduction responses with the monocular goggles-based system were lower than the binocular remote-video camera system, suggesting the need for different threshold criteria for pathological values for gain and gain asymmetry for binocular and monocular systems. The greater comfort of the remote-video relative to goggles-based systems, and the fewer numbers of impulses required renders remote-video better adapted for clinical applications, especially for young children and some neurological patients.

## INTRODUCTION

The vestibular system plays a fundamental role in balance, gaze stabilization and normal postural, motor and cognitive development (Rine et al. 2004; Braswell & Rine 2006; Rine & Wiener Vacher 2013; Inoue et al. 2013; Wiener-Vacher & Wiener, 2017; Wiener-Vacher et al. 2018; Rine 2018; Kimura & Kaga 2022; Maes et al. 2024; Janky et al. 2024a; Wiener-Vacher et al. 2024). To detect and characterize vestibular disorders, a comprehensive battery of tests is now performed in clinics to evaluate the semicircular canals (SCCs) which detect head rotation, and the otolith organs which respond to head translation and gravity. The vestibular system stabilizes vision during rapid head movements through the vestibulo-ocular response (VOR). During head rotations the VOR counter-rotates the eyes synchronously in the same plane but in the opposite direction to maintain uninterrupted gaze. This is quantified as the VOR gain, the ratio of eye velocity to head velocity. Various clinical tests assess different frequency ranges of VOR. The head impulse test (HIT) is widely used in clinics to assess the compensatory eye movements in response to application of sudden, rapid, small amplitude head rotations applied successively on the patient’s head in the planes of each of the six SCCs while the patient maintains gaze on a fixed target (Halmagyi et al. 1990; MacDougall et al. 2015). In cases of severe SCC dysfunction, the VOR does not sufficiently compensate for the head rotation, and the eye deviates from the target, then returns to the target with a corrective saccadic eye movement (Halmagyi et al. 1990; MacDougall et al. 2015). These corrective saccades can occur after the head impulse (“overt” saccades) or during the head impulse (“covert” saccades), and their association with a low value of VOR gain indicates SCC dysfunction. Automated methods for video recording during head impulses (vHIT) are available for guiding the clinician in applying proper head impulses, measuring VOR, calculating its gain, and detecting covert and overt saccades (MacDougall et al. 2009; McGarvie et al. 2015; Janky et al. 2017).

The commercially available vHIT systems used for diagnosis of vestibular pathologies employ different recording devices, methodologies and algorithms to compute VOR gain. One type of system integrates an infrared camera in goggles that are tightly affixed to the patient’s head in order to record the movements of one eye (monocular recording) coupled with an accelerometer for recording head velocity (e.g. EyeSeeCam® Interacoustics®, Denmark; Korsager et al. 2016; Striteska et al. 2023; Janky et al. 2017, 2024b) and Otometrics®, referred to here as “Goggles” (ICS Impulse®-Natus, Denmark); Weber et al. 2009; MacDougall et al. 2009; MacDougall et al. 2013; McGarvie et al. 2015; Janky et al. 2017; Felipe et al. 2021; see Figure 1). Another type of vHIT system uses a remote video camera to record and measure relative positions of both eyes (binocular recording) and the head (from facial features) from the same video image (e.g., Synapsys®, referred to here as “Remote”, Synapsys VHIT®, Inventis, Italy; Ulmer et al. 2011; Murnane et al. 2014; Wiener-Vacher, & Wiener 2017; Janky, et al. 2024a).

**Figure 1.**
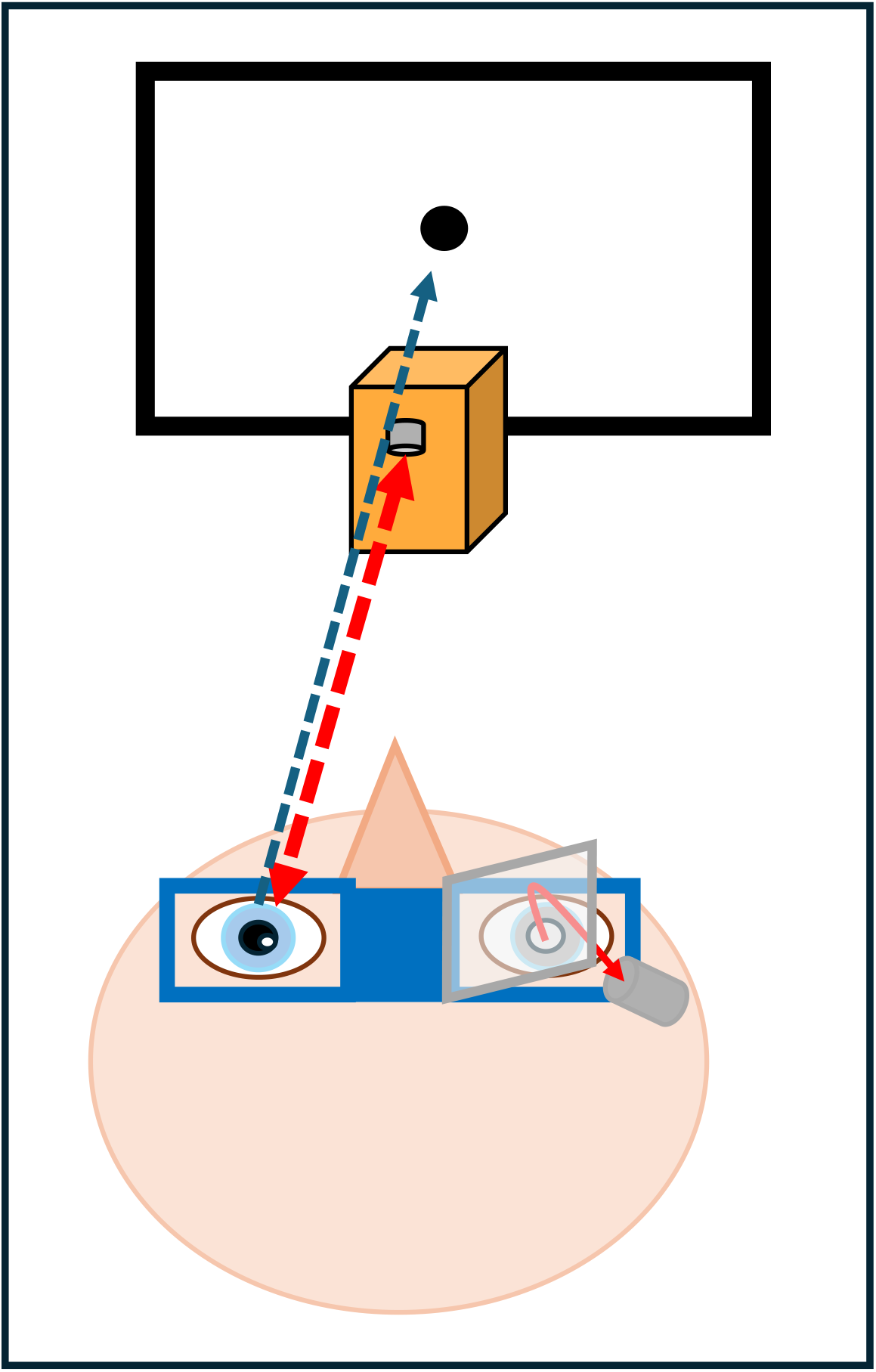
Experimental setup for the simultaneous recording protocol. The subjects fixated with the left eye on the target (black dot on the wall at 120 cm from the subject). In Goggles (blue goggles with integrated camera and mirror both in gray), right eye movements are recorded from the reflection of the right eye in the mirror (red arrow). The accelerometer is integrated in the goggles frame near the camera and is not shown here. The Remote camera (orange box) records the facial features during head movements and sends a laser beam that is reflected by the subject’s pupil (red bidirectional dotted line).

Various methods for calculating gain are used in different systems. Remote finds an optimal fit between head and eye velocity curves within a software-selected window (via a least-squares best fit procedure), then averages the gain at each time point on the two curves. The Goggles method takes the ratio of the areas under the eye velocity and head velocity curves. Some other goggles-based techniques measure the gain at pre-selected time points on the curves. Variable numbers of head impulses are applied in each plane of rotation, and dedicated software aims to reject artifacts. Then gains are computed by averaging over the remaining traces for each canal. In the literature, observed values of normal mean VOR gains vary for various goggle-based as well as remote detection vHIT systems but, in general, they are greater than or equal to 0.80 in the absence of pathology (Murnane et al. 2014; McGarvie et al. 2015; Janky et al. 2017, 2024b; Wiener-Vacher & Wiener 2017; Agrawal et al. 2019; Striteska, et al. 2023).

In normal subjects, goggle-based systems, with monocular recording of the right eye, detect asymmetry in the VOR gains from the two head impulse directions (with VOR gains from leftward head impulses lower than those from rightward head impulses; Weber et al. 2008; McGarvie et al. 2015). Such gain asymmetries are less pronounced for binocular than for monocular recordings (Weber et al. 2008; Takahashi et al. 2019, Striteska et al. 2023). This is attributed to the physiological asymmetry between conjugate eye movements during head rotation with the amplitude of adduction (inward) eye movements greater than for abduction (outward) eye movements (Weber et al. 2008; Takahashi et al. 2019). This may explain some discrepancies in results between different vHIT devices found in the literature. In normal binocular recording conditions, Remote calculates a mean gain between both conjugate eye movements, averaging mean gains for adduction and abduction movements. However, for monocular operation, it reports only the gain from the recorded eye, and thus also gives asymmetric responses to leftward and rightward head impulses.

Doubts were cast on the reliability and stability of the Remote system relative to goggle-based vHIT systems by van Dooren and colleagues (2020) who found unstable traces and inaccurate values of gains in Remote. In contrast, Janky and colleagues (2024b), also compared responses to different head impulses by these systems and found their results to be generally comparable. We hypothesize that van Dooren and colleagues’ problematic results with Remote may have been due to their procedure of resampling the remote camera data at a different rate, then taking the derivative of the resulting curves. The present study aims to reconcile these two studies with simultaneous recordings from both systems to the same head impulses using only the respective dedicated analysis software packages with no further reprocessing of the signals.

This is an important issue since while all vHIT systems can be used in most adults, goggles-based systems are not feasible for certain populations. Their integrated infrared camera and accelerometer, all attached tightly to the patient’s head with an elastic headband (e.g., EyeSeeCam®, Otometrics®), are uncomfortable for, poorly adapted for, and not tolerated by very young children (Bachmann et al. 2018; Dasgupta et al. 2025) and some other patient groups (e.g. older patients, neurological patients). Thus, a Remote camera system (e.g., Synapsys-Inventis®) is more suitable for testing these subjects since nothing is in contact with the head (Wiener-Vacher & Wiener 2017; Bachmann et al. 2018; Wiener-Vacher et al. 2024; Janky et al. 2017, 2024a). But it is important to first confirm the validity of the latter to permit assessment of SCC function for children including the very young (as early as 3 months of age) who can suffer from vestibular pathology and require timely comprehensive vestibular assessment and appropriate therapy to prevent sensorimotor and cognitive developmental delays (Wiener-Vacher & Wiener 2017; Wiener-Vacher et al. 2018, 2024; Janky et al. 2024a).

Previous studies have compared vHIT systems with data from different head impulses in the same subjects, leading to possible confounds. In a comparison of several vHIT systems with different head impulses, Janky and colleagues (2024b) reported that the head velocities were higher for stimuli applied with the goggle-based system than those applied for Remote. Other studies also compared different vHIT systems (Agrawal et all. 2014; Pietkiewicz et al. 2017; Janky et al. 2017, 2024b; Lee et al. 2018; van Dooren et al. 2020; Elsherif 2021; Felipe 2021; George et al. 2023) with some contradictory results, again from different head impulses. It is possible that operators might apply head impulses with different characteristics which could affect the observed gains and could underlie some of the discrepancies reported between results of the respective systems (Weber et al. 2008). Thus, here we compare VOR gains from goggle-based and remote systems, both processing eye movement signals from the same head impulses. A novelty here is analysis at the level of individual traces rather than averages of gain values in order to help pinpoint differences between the systems and their dedicated analysis programs, including failures to reject artifacts.

Our principal finding is that the gains from individual head impulses of the goggle-based and remote video systems are correlated. Gains from Goggles were lower and dispersions of gain data distributions tended to be higher. The systems computed different values of peak velocity of head and eye movements. VOR gain values were normal however, since gain computations take the ratio of eye and head velocity values. More unrejected artifacts remained with the Goggles system than Remote, although they could still lead to normal gains. We compare the treatment of artifacts, and failure to reject them, to help better understand the reasons for discordant results between the two systems.

## MATERIALS AND METHODS

### Participants

The study cohort consisted of 31 healthy volunteer subjects with no known history of vestibular impairments (15 females, 16 males; mean age = 47.2 years, range = 22–87 years). Subjects were divided into two overlapping groups: 21 participated in the simultaneous recording protocol (11 females, 10 males; mean age = 53.4 years, range = 26–87 years), and 16 participated in control experiments (6 females, 10 males; mean age = 34.4 years, range = 22– 77 years). Six of these subjects participated in both protocols. Further details are provided in Table 1.

**Table 1.**
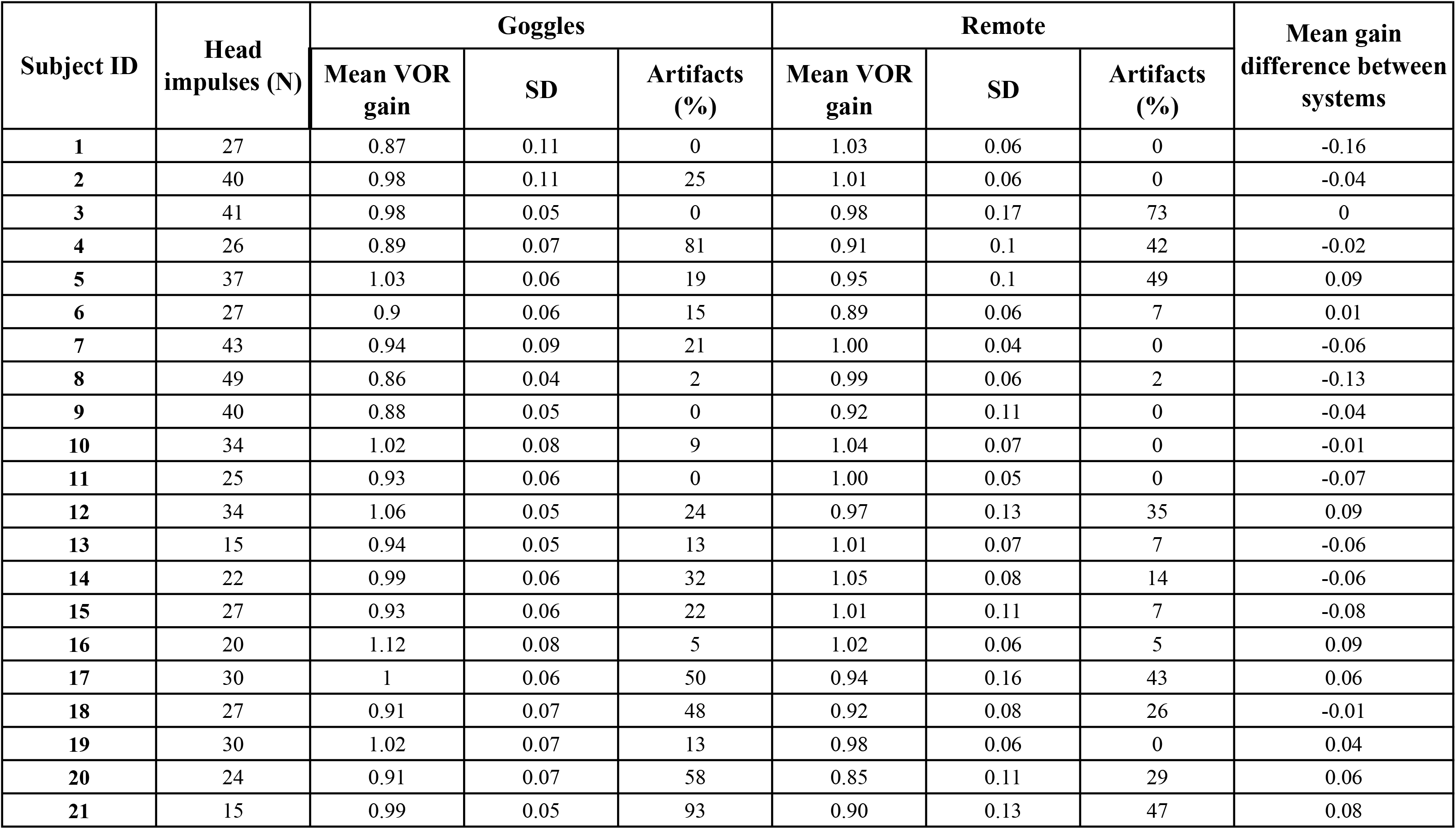
Averaged mean gains, and number of head impulses performed for each of the 21 subjects following the Remote simultaneous protocol.

| **Subject ID** | **Head impulses (N)** | **Goggles** |  |  | **Remote** |  |  | **Mean gain difference between systems** |
|  |  | **Mean VOR gain** | **SD** | **Artifacts (%)** | **Mean VOR gain** | **SD** | **Artifacts (%)** |  |
|---|---|---|---|---|---|---|---|---|
| **1** | 27 | 0.87 | 0.11 | 0 | 1.03 | 0.06 | 0 | -0.16 |
| **2** | 40 | 0.98 | 0.11 | 25 | 1.01 | 0.06 | 0 | -0.04 |
| **3** | 41 | 0.98 | 0.05 | 0 | 0.98 | 0.17 | 73 | 0 |
| **4** | 26 | 0.89 | 0.07 | 81 | 0.91 | 0.1 | 42 | -0.02 |
| **5** | 37 | 1.03 | 0.06 | 19 | 0.95 | 0.1 | 49 | 0.09 |
| **6** | 27 | 0.9 | 0.06 | 15 | 0.89 | 0.06 | 7 | 0.01 |
| **7** | 43 | 0.94 | 0.09 | 21 | 1.00 | 0.04 | 0 | -0.06 |
| **8** | 49 | 0.86 | 0.04 | 2 | 0.99 | 0.06 | 2 | -0.13 |
| **9** | 40 | 0.88 | 0.05 | 0 | 0.92 | 0.11 | 0 | -0.04 |
| **10** | 34 | 1.02 | 0.08 | 9 | 1.04 | 0.07 | 0 | -0.01 |
| **11** | 25 | 0.93 | 0.06 | 0 | 1.00 | 0.05 | 0 | -0.07 |
| **12** | 34 | 1.06 | 0.05 | 24 | 0.97 | 0.13 | 35 | 0.09 |
| **13** | 15 | 0.94 | 0.05 | 13 | 1.01 | 0.07 | 7 | -0.06 |
| **14** | 22 | 0.99 | 0.06 | 32 | 1.05 | 0.08 | 14 | -0.06 |
| **15** | 27 | 0.93 | 0.06 | 22 | 1.01 | 0.11 | 7 | -0.08 |
| **16** | 20 | 1.12 | 0.08 | 5 | 1.02 | 0.06 | 5 | 0.09 |
| **17** | 30 | 1 | 0.06 | 50 | 0.94 | 0.16 | 43 | 0.06 |
| **18** | 27 | 0.91 | 0.07 | 48 | 0.92 | 0.08 | 26 | -0.01 |
| **19** | 30 | 1.02 | 0.07 | 13 | 0.98 | 0.06 | 0 | 0.04 |
| **20** | 24 | 0.91 | 0.07 | 58 | 0.85 | 0.11 | 29 | 0.06 |
| **21** | 15 | 0.99 | 0.05 | 93 | 0.90 | 0.13 | 47 | 0.08 |

This prospective study took place in our research center between May 2023 and January 2026. It was approved by an institutional Board as research program involving human participants on February 18, 2022. The study complies with the data protection authority (Clinical Trials.gov registration number is NCT05312983). Informed consent was obtained from all subjects for inclusion prior to study participation, which was conducted in accordance with the Declaration of Helsinki.

### Head and eye movement recording systems

Goggles and Remote vHIT systems differ in their method of detecting and recording the movements of the eye (pupil) and the head (see Figure 1). Goggles uses two devices, an infrared video camera (250 frames per second) mounted to the right of the right eye (thus recording the movements of only the right eye), detecting the pupil through a half-mirror, and a triaxial gyroscope built into the frame of the goggles to record the head velocity. Remote’s camera (100 frames/s) is mounted 90 cm away from the eye. From the video image, it detects facial features and the positions of both eyes (binocularly recording) from reflections from the pupils of a laser directed at them from the camera mounting. Video signals from both devices were monitored on computer screens by Open Broadcaster Software (OBS® Studio version: 30.1.2; https://obsproject.com/) for all simultaneous recording sessions.

### Stimulation

Head impulses were applied only in the horizontal plane of the lateral semicircular canals (because head impulses are not as easily applied in the other planes in a reproducible manner). Head impulses were rapid, low amplitude rotations (∼5-20°). The head velocities were superior to 150°/s as measured by the Goggles system (values are reported below). Horizontal leftward and rightward head impulses were applied in a pseudorandom sequence. The head impulses satisfying both systems’ requirements for velocity rotation trajectory and absence of detectible artifacts were collected with a minimum of 15 and a maximum of 49 head impulses per subject (mean = 21, SD = 8.0), depending on the tolerance of the subject to the head impulses and the variable success rate of simultaneous recordings among the subjects (see Table 1). Head impulses were applied to all but one of the subjects by the same staff scientist with 11 years of experience with vHIT. The remaining subject’s results were consistent with the others.

### Adaptations of the respective systems for simultaneous recording

To operate the two systems simultaneously, we had to make some modifications to their normal configurations (see Figure 1):

1. The distance of the gaze fixation target from the subjects was fixed at 1.2 m from the subject.
2. Since Remote detects the color black as the pupil, it was necessary to avoid any possible “false pupil” detection from other black points on the surface of the goggles. Therefore, the Goggles frames were painted matte white.
3. In Goggles, the subject’s eye is normally recorded from its reflection from a partially reflecting mirror integrated in the goggles, while it also permits the subject to view the target with this eye. The outside of the mirror was covered with a matte white screen fixed to the frame to avoid erroneous detections by Remote. Thus, this blocked the subjects’ view of the target from the right eye for both systems.

These modifications changed some functionalities of both devices, particularly for Remote. Firstly, Remote, which was designed for binocular recording, was reduced to monocular left eye recording. Also, detection of facial features was partly masked by the Goggles’ frame and the painted half-mirror, which could reduce Remote’s accuracy in measuring head position. Covering the right eye (necessary to avoid any unwanted reflections on the mirror integrated into the Goggle’s frame) may have disrupted the fixation of the gaze on the target with the left eye retaining unobstructed vision.

Before performing the tests, Remote requires taking an initial video image of the eye and facial features and detecting the relative position of both pupils to the head. After this, the Goggles frame was securely strapped to the subject’s head, and Goggles was calibrated by asking the subject to follow the movements of a two-point laser projected on the wall (in accordance with the manufacturer’s instructions).

The two systems have different algorithms for calculating VOR gains as well as automatic detection and exclusion of covert saccades and of artifacts. For the Goggles system (McGarvie et al. 2015), the onset of each head impulse is defined as occurring 60 ms before the peak of the head acceleration while the end of the head impulse is registered when the head velocity curve returns to a value of zero. Saccades and artifacts are identified by an eye acceleration criterion and are removed from the trace. Then linear interpolation replaces the removed saccade or artifact space in the eye velocity curve. VOR gain is calculated as the ratio of the areas under the corrected eye and head velocity curves during the head impulse.

The Remote system computes head and eye positions from the video images, and their velocities are derived by the software (Murnane et al. 2014; Hansson & Salzer 2021). The onset of each head impulse is estimated to occur 40 ms before the peak value of head acceleration while the end of the head impulse corresponds to the head reaching zero velocity again. The Remote algorithm systematically excludes data acquired during eyeblinks since its head velocity computations are based upon facial features. If artifacts or corrective saccades deviate the eye orientation by more than 2° relative to the target, the algorithm detects the corresponding inflection point in the eye velocity curve and rejects points on the eye movement curve after this. For gain calculation, first a least-squares fitting method is applied to optimally align the head and eye velocity curves. For all points on the head and the eye velocity curves, the ratios are taken, then averaged to give a mean gain value for the trace. For the binocular recording the system calculate the average gain between the two eye recordings (Murnane 2014).

Only those responses to head impulses not rejected by either of the systems’ software analysis packages were retained for analyses. These signals were not modified by supplemental processing or changing frame rate before analyses. No traces were manually corrected or curated for remaining artifacts. To study artifacts, each recording was checked by the same scientist vHIT expert for when the recorded traces of the eye velocity and the head velocity deviated from the true VOR as defined by Castillo-Bustamante et al. (2024). Most of the artifacts for Goggles are a direct consequence of the slippage of the strap that maintains the Goggles’ recording devices fixed on the head during the head impulse (Agrawal et al. 2014; Mantokoudis et al. 2015; McGarvies et al. 2015, Suh et al. 2017).

Control experiments were carried out to determine the impact of the simultaneous recording protocol on results from the two devices. One of these experiments involved comparing the recordings made by the remote camera system from the left eye with the Goggles frame in place (conditions similar to those of the simultaneous protocol) and without the Goggles frame. A second control experiment compared monocular recordings from the right eye with the Goggles only: first, when the right eye was not occluded, then, with the vision from the right eye occluded (similar to the simultaneous protocol). Normal operating condition were finally recorded and compared between both systems (binocular Remote and monocular Goggles with right eye uncovered).

#### Data analysis

The statistical analyses were carried out using MATLAB (R2025b, The MathWorks Inc., Natick, MA, USA) without the use of any additional toolboxes. All non-parametric tests (Mann-Whitney U test, Wilcoxon signed-rank test, Spearman’s rank correlation, the Morgan-Pitman test and the Siegel-Tukey test) were implemented as custom written functions.

To plot the distributions of VOR gain values, smoothing kernel density estimates were generated using the *ksdensity* function (MATLAB). A fixed bandwidth of 0.02 was applied to all estimates. Data were not normally distributed (Shapiro–Wilk test, p > 0.05). Thus, the results are expressed in terms of median, and inter-quartile range (IQR). Non-parametric tests were used for analyses: Mann-Whitney U test/Wilcoxon rank sum test (referred to as Wilcoxon), and Siegel-Tukey and Morgan-Pitman tests to compare dispersions of distributions.

## RESULTS

A total of 633 out of 2150 head impulses elicited paired responses from both systems that were validated by their respective algorithms. This low success rate (31%) was due technical issues related to the constraints imposed by the simultaneous recording protocol and calibration issues (discussed below).

### Comparison of single impulse responses in the two systems

In order to directly compare the two systems, we examine their responses to single head impulses (bearing in mind that in clinical assessments, these responses are averaged to yield mean VOR gain values separately for each head impulse direction, corresponding to the respective semicircular canals). In data combining leftward and rightward head impulses, the gains of individual paired traces from the two systems were correlated (Spearman test: ρ = .11, N = 633, p = .006). For all single recording traces, the distribution of VOR gains was significantly higher and closer to 1.0 in Remote (median = .99) than Goggles (median = .95; Wilcoxon signed-rank test, n = 633, p < .001; Figure 3A). Most of the individual head impulses (90%; N = 572) yielded normal VOR gain values (≥ .80) for both Goggles and Remote (Figures 2A-D, 3A, B). For each of these healthy subjects, averaging all of their single traces yielded normal mean values for each canal.

**Figure 2.**
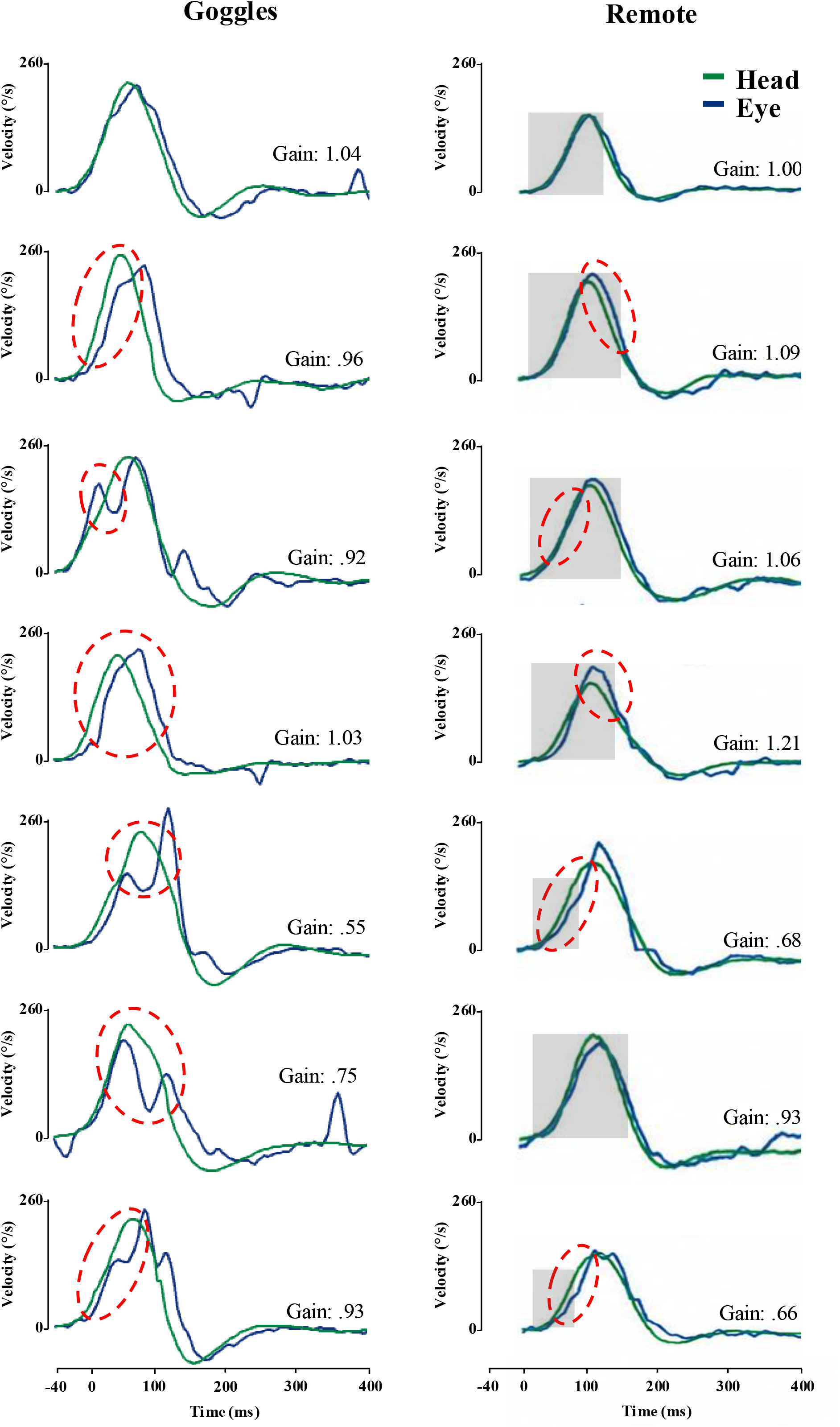
Single simultaneous traces with examples of artifacts not detected by the Goggles or Remote dedicated software packages. Head velocity traces are shown in green and eye velocity traces in blue. Since responses from both vHIT systems were obtained for a single head impulse the traces of head velocities were precisely matched for each stimulation. The difference of velocities reported by each algorithm for the same head impulse is represented on the y axis for Goggles and Remote. The red dotted circles indicate validated artifacts. For Goggles, the gain is calculated by comparing the area under the eye velocity curve to the area under the head velocity curve. For Remote, the shaded gray rectangle corresponds to the period selected for analysis by the program, excluding most artifacts, where the best fit between the eye velocity and head velocity curves is used to calculate the gain. In C, E, F and G, the artifacts in Goggles traces are characteristic of a slippage of the device on the head during the head impulse (biphasic bump). A) For reference, traces without artifacts showing normal gains (≥ .80) in both systems. Eye and head velocity curves fit well. Note the head and eye velocities are lower for Remote than Goggles. B) Although artifacts appear on the two traces, the algorithms of both systems corrected them and the gains are normal. C) The Goggles trace show artifacts’ positive and negative components that cancelled out when integrated in the area under the eye velocity curve, leading to calculation of a normal gain. Remote did not register artifacts and also gave a normal gain value. D) Although gains are normal in both systems, the artifact in Remote overestimates the gain. Goggles show a time lag of the eye velocity curve, but this has no impact on the area under this curve. E) Artifacts are present in traces from both systems, and the algorithms of both systems underestimate the gain. The Goggles algorithm computed a low gain (.55) because the artifact decreased the area under the eye velocity curve. The very limited window selected by Remote to exclude the part of the curve with artifact, led to compute the initial time lag of the eye curve as low gain value (.68). F) The gain calculated by the Goggles algorithm is abnormally low (.75) because the large artifact decreases the area under the eye velocity curve, Remote does not have this artifact and gave a normal gain value. G) In Goggles, artifacts’ positive and negative components cancelled out when integrated in the area under the eye velocity curve and gave a normal gain. The time lag of the eye velocity trace did not alter the area under the eye velocity curve. For Remote, the association of artifacts and delayed eye velocity curve render the fitting between the two curves difficult. Remote algorithm selected a small window of analysis that includes the initial time lag of the eye velocity (before the onset of the VOR) in the period of gain calculation, leading to a low gain (0.66) as in (E).

**Figure 3.**
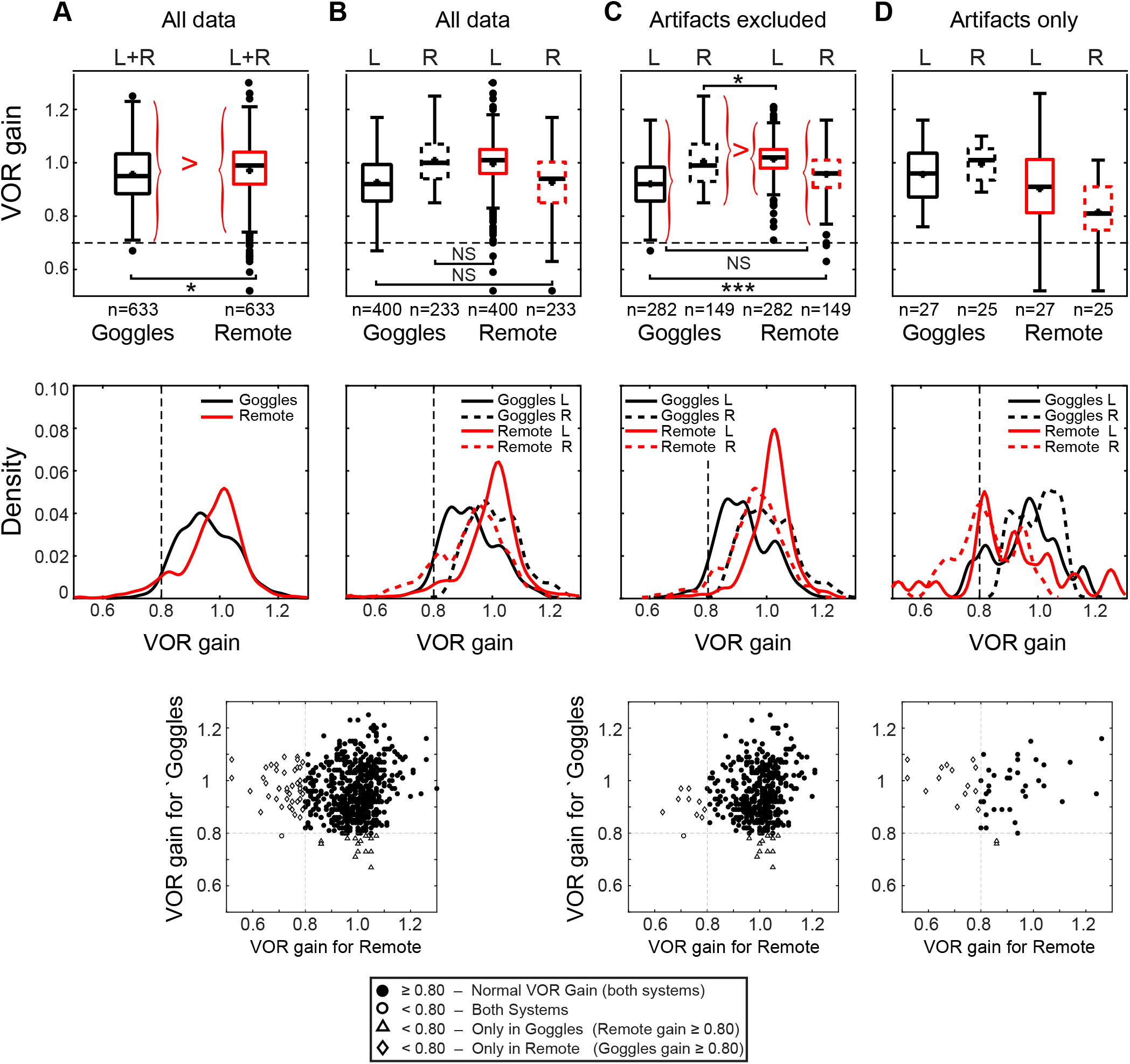
Comparison of VOR gains from single traces obtained with Goggles and Remote from the same impulses with and without unrejected artifacts. * - p<0.05, *** - p<0.001, NS - no significant difference in distributions with the Mann-Whitney U test. Braces linked with > indicate which IQR is significantly greater (p<0.001) dispersions of the Goggles distributions. L-Leftward head impulses; R-Rightward head impulses. A) Distribution of gain values from individual head impulses for the entire data set (n=633). The VOR gains are lower for Goggles than Remote (Wilcoxon) while the data dispersion is greater for Goggles. (Morgan-Pitman test). Top panel) Boxplots of the distributions. The medians are horizontal lines dividing the boxes in two and crosses indicate the means. The upper and lower sides of each box indicate the third and first quartiles which delimit 75% and 25% of the data sets respectively. Thus, the height of each box indicates the interquartile range (IQR). The whiskers show minimum and maximum values of the data (excluding outliers). Dots beyond the whiskers correspond to outliers. Middle panel) Density plots of the data set for the two systems. Bottom panel) Scatterplot of the values of the VOR gains of the two systems from simultaneous recordings. Unfilled symbols indicate gain values less than 0.8 for one or both systems. B) Data from A separated into leftward and rightward head impulses. (same format as in A) Comparisons of leftward vs rightward head impulses for each system show their asymmetry of VOR gains (Mann-Whitney U-test). Statistical comparisons between VOR gains of head impulses inducing eye adduction or abduction (Goggles L vs Remote R and Goggles R vs Remote L) compare both systems results without the confound of asymmetry due to different eyes being recorded in the simultaneous protocol. There are no significant differences between Remote and Goggles in the distributions of VOR gains for abduction or adduction responses for (Mann-Whitney U test, p=0.784). (Goggles rightward impulses n=233; Remote leftward head impulses n=400) C) As in B, but excluding traces with unrejected artifacts (n=451/633). Gains are significantly higher and dispersion lower for Remote than Goggles mostly for head impulses inducing eye abduction (red and black continuous lines). D) VOR gain distributions of the traces with unrejected artifacts that were excluded in C (n=202).

The dispersion of the VOR gain distribution for individual head impulses was significantly greater for Goggles (Morgan-Pitman test: p = .014; Figure 3A). The dispersions of the distributions of the VOR gain values in Goggles and Remote had inter-quartile ranges (IQR) of .14 [quartiles .89-1.03] and .12 [.92-1.04] respectively. Further analyses below explore the reasons for the dispersion of the data and the presence of low gain values.

### VOR gain dependence on head impulse direction in monocular recordings

In these monocular simultaneous recordings, there were significant asymmetries in VOR gains depending on head impulse direction (Figure 3B; Mann-Whitney U-test p<.001) as previously observed by several authors. The VOR relative asymmetry ((|mean right gain – mean left gain|/(mean right gain + mean left gain)) was 3.6% for Remote and 4.1% for Goggles (Figure 3B). This asymmetry likely contributed to the width of the dispersions in Figure 3A.

As evoked in the Introduction, we compared VOR gains for head impulses inducing adduction eye movements for the two systems (Goggles rightward head impulses for the right eye vs Remote leftward head impulses for the left eye) and this showed no significant difference in gains (Mann-Whitney U-test, p = .784) (Figure 3B). Similarly, there was no significant difference in gains for head impulse directions corresponding to the eyes moving in abduction (Goggles leftward vs. Remote rightward head impulses; Mann-Whitney U-test, p = .248). Thus, the slight difference in overall gains in the combined data (Figure 3A) was no longer significant. To further examine the data distributions, here forth all comparisons between the two systems take head impulse direction into account.

### Artifact-free data in the simultaneous recording protocol

Artifacts were not rejected automatically by the systems in 32% (202/633) of the head impulses. Such artifacts occurred in Goggles only (43%; 87/202), Remote only (31%; 63/202) or in both (26%; 52/202); Table 2). We examined all traces and removed those with remaining artifacts that had not been rejected (“unrejected artifacts”) by the respective analysis packages (Figure 3C). In these pairs of artifact-free traces, the VOR gains from the respective systems were again correlated (Spearman test: ρ = .16, N = 431, p = .001). Comparing Goggles and Remote in artifact-free data, VOR gain distributions were significantly different for adduction (respective medians of .92 and .96; Mann-Whitney U test, p=.043) as well as abduction responses (medians .99 and 1.02; Mann-Whitney U test, p<.001; Figure 3C). Overall, the dispersion of the gain distribution was greater for Goggles (IQR=.14) than for Remote (IQR=.09; Morgan-Pitman, p=.001; not shown). Dispersion was also greater for Abduction but not for adduction values (respective IQR’s of .14 and .07: Siegel-Tukey, p=.001) (Figure 3C).

**Table 2.** Incidences of normal versus low (<0.80) VOR gains obtained from single traces with and without unrejected artifacts for Goggles and Remote systems

|  | **No artifacts in Goggles and Remote** | **Artifacts in Goggles and Remote** | **Artifacts in Goggles only** | **Artifacts in Remote only** | **Total** |
|---|---|---|---|---|---|
| **Normal gain in Goggles and Remote** | 409 | 36 | 83 | 44 | 572 (90.4%) |
| **Low gain in Goggles and Remote** | 1 | 0 | 0 | 0 | 1 (0.2%) |
| **Low gain in Goggles only** | 12 | 2 | 2 | 0 | 16 (2.5%) |
| **Low gain in Remote only** | 9 | 14 | 2 | 19 | 44 (7%) |
| **Total** | 431 (68.1%) | 52 (8.2%) | 87 (13.7%) | 63 (10%) | 633 (100%) |

### Unrejected artifacts in the simultaneous recording protocol

A total of 10% of the head impulses (61/633) had low VOR gains (<.80; Figure 3A) with no covert or overt catch-up saccades (44 for Remote, 16 for Goggles, and one for both, Table 2). Low gains were associated with artifacts in 33 Remote traces (e.g., Figures 2E and G) and 4 Goggles traces (e.g., Figures 2E and F). In Remote, low gains could result from an unrejected artifactual trace when the algorithm analyzed only part of the trace (Figures 2E and G). These artifacts broadened the dispersion of the Remote VOR gain distribution in the simultaneous protocol (Figure 3A, leading to low gains, as observed for rightward head impulses (compare Figures 3B, C and D).

In some cases, the Goggles system registered an eye velocity curve with multiple peaks, while this was not found in the corresponding simultaneously recorded Remote traces (Figures 2C, E, F, G). However, in some cases like Figures 2C and G, these artifactual fluctuations fortuitously averaged out to yield normal gains for Goggles (as noted by McGarvie and colleagues in 2015 to be a feature of the “robustness” of the Goggles algorithm).

### Peak head and eye velocities are lower in Remote than Goggles

Interestingly, the two systems registered different peak head and eye velocities from the same head impulses (e.g., Figure 2A). In artifact-free data, Remote peak head velocities (median 182°/s, IQR: 31) were 48.9°/s (21%) lower than Goggles (median 235°/s, IQR: 39.2; Wilcoxon signed-rank test p<.001, n=431). Remote peak eye velocities (median 183.4°/s, IQR: 34.8) were 38.7°/s (18%) lower than Goggles (median 221°/s, IQR: 5.4; Wilcoxon signed-rank test p<.001, n=431). The scatterplots and histograms in Figure 4A have sharp cutoffs at 150°/s for Remote only. This is consistent with low values for Remote leading to rejection of values that were estimated as greater than 150°/s by Goggles.

**Figure 4.**
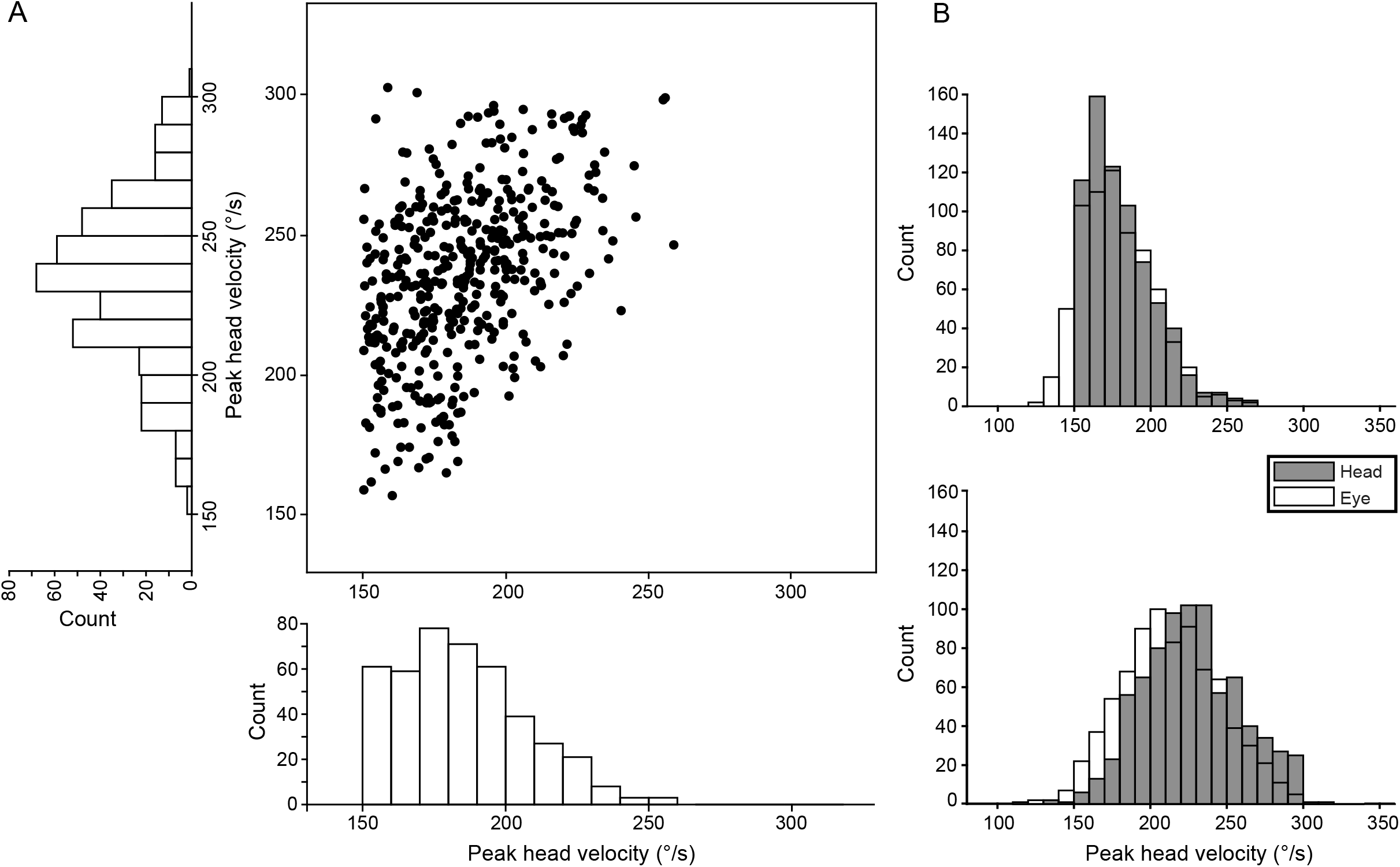
Comparison of peak head and eye velocities of the two systems. A) Each point in the scatterplot represents peak head velocities recorded simultaneously from Remote and Goggles from single head impulses in artifact-free data (ρ = 0.45, p < 0.001, n = 431). The respective distributions are shown in the histograms. B) Distributions of peak head and eye velocities in control experiments under normal operating conditions with no simultaneous recordings.

This differences in eye and head velocities and sharp cutoff of data points below 150°/s in Remote was confirmed in control experiments under normal operating conditions (Figure 4B). The leftward shift of the peak eye velocity distribution in Goggles (median 221°/s) relative to the peak head velocity distribution (median 235°/s, Figure 4B) likely corresponds to the greater dispersion and lower gains from leftward head impulses, as discussed above. In Remote, the head and eye peak velocity distributions overlap, consistent with the nearly identical values of their medians (182°/s and 183.4°/s) and the median gain values near 1.0 in the control experiments (presented below). This suggests that the underestimation of the head velocity by the Remote system is applied proportionally to both head and eye velocities and does not impact their ratio for the gain calculations.

### Effects of adaptations for the simultaneous protocol on the comparison of the two systems

To directly observe how the simultaneous recording protocol affected the results from the two systems, we performed control experiments where each system was recorded independently under normal operating conditions, with monocular and binocular recording conditions for Remote, with right eye viewing obscured or unobscured with Goggles. There were 16 subjects, (6 females, 10 males; mean age = 34.4 years, range = 22–77 years, as indicated in Table 1). Six of these 16 subjects participated in both simultaneous and control protocols.

### Effect of the simultaneous recording protocol on the Remote system

With the standard Remote binocular recording (allowing binocular viewing and video access to both eyes and all facial features), responses to rightward (n = 344) and leftward (n = 358) head impulses were equally easy to obtain with only 16% rejected by the system, unlike the simultaneous protocol (reported above). Importantly, very few binocular traces (4/702, all rightward in the same subject) had gains lower than .80 (Figure 5A) and none had unrejected artifacts, or catch-up saccades

**Figure 5.**
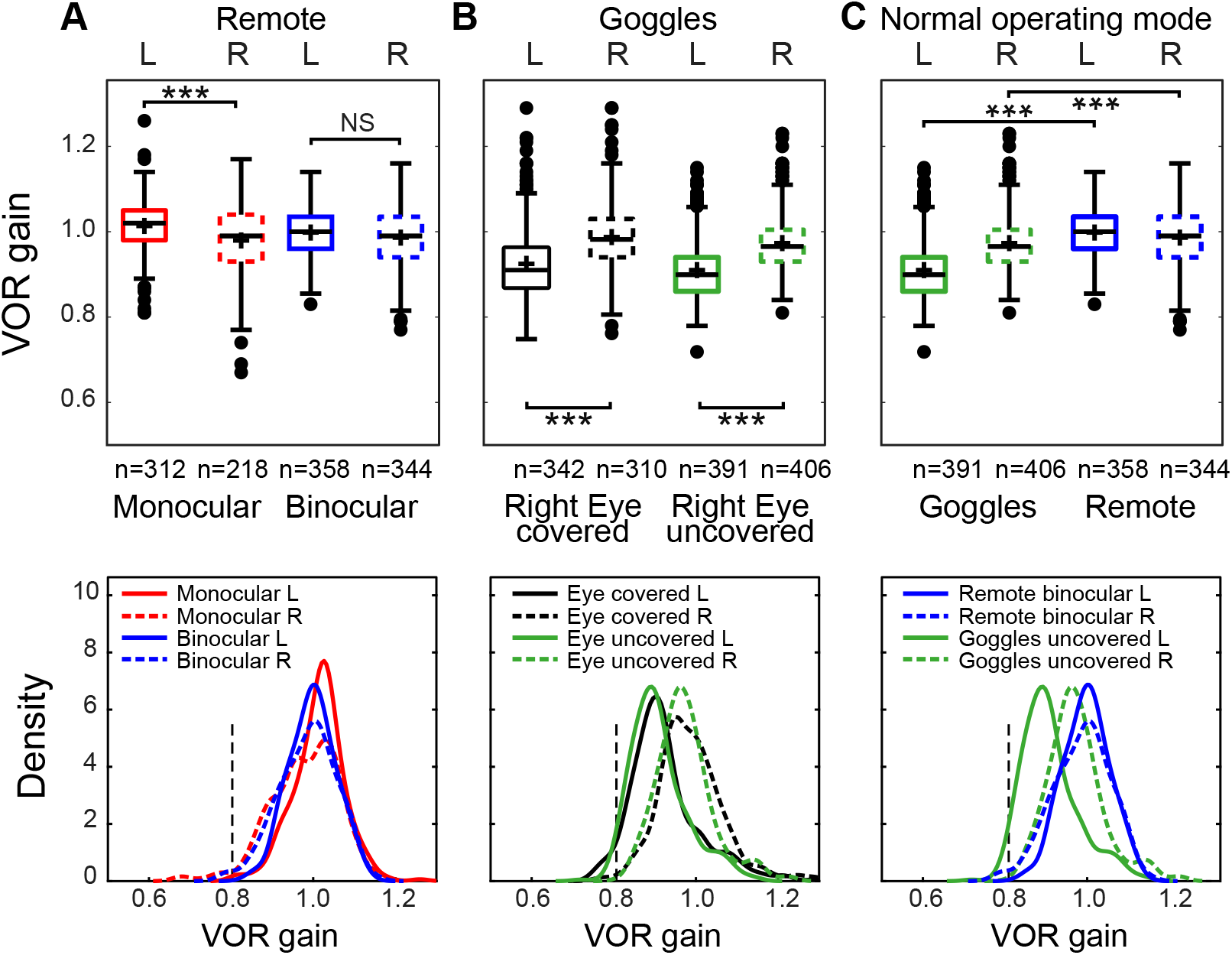
VOR gains obtained in the control experiments comparing gains from normal operating conditions for the two systems, and simulating conditions of the simultaneous recording protocol. Each condition was tested with different head impulses. Same format as in Figure 3. (A) Comparison of gains between the Remote monocular with right eye covered (in red) and binocular (in blue) recording conditions. (B) Comparison of gains between Goggles monocular viewing “covered” (in black) and Goggles monocular viewing “uncovered” (in green) conditions. (C) Comparison of gains under normal operating conditions binocular Remote (in blue) and Goggles monocular “uncovered” (in green) (data taken from A and B).

With the control Remote monocular left eye recording (right eye covered by the Goggle device), the gains for rightward head impulses (provoking abduction of the left eye) were lower than for leftward head impulses (Figure 5A; medians .99 and 1.02, Mann-Whitney U test, p<.001). This is consistent with the simultaneous protocol results where (for the left eye) rightward impulse responses were lower than leftward (Figure 3C; medians of .96 and 1.02; Mann-Whitney U test, p<.001). However, for the control binocular recordings, this comparison was no longer significant (Mann-Whitney U test, p=.057). Note that with normal binocular operation, the Remote system averages the eye velocity responses from the two eyes and median gains for leftward and rightward impulses were .99 and 1.00 respectively.

### Effect of the simultaneous recording protocol on the Goggles system

To evaluate how the simultaneous recording protocol may have affected Goggles performance (Figure 5B), we compared responses obtained in 16 subjects with Goggles with the right eye viewing obscured (“covered condition”) and the normal operating mode (with right eye viewing “uncovered”). With the standard Goggles (right eye uncovered) monocular recordings, 344 of 1141 traces had artifacts rejected by the system (30%, as compared with 16% for Remote under normal operating conditions). Of the remaining 797 traces, only 22 (3%) had artifacts unrejected by the system. This compares favorably with the value for the simultaneous protocol (22%). In covered and uncovered conditions, the VOR gains distributions for leftward head impulses (medians .90 and .91) were lower than for the rightward head impulses (medians .98 and .97) as found in the simultaneous recordings (Mann-Whitney U test, p=.022 and .007). Thus, the asymmetry of gains in monocular recordings did not result from the simultaneous recording protocol, as expected

### Comparing the two systems under normal operating conditions

Figure 5C compares the results of Figures 5A and 5B for the two systems under normal operating conditions in control (non-simultaneous recordings) tests. As in the simultaneous recordings, overall, the distributions of gains were significantly lower for Goggles (median = .94 for Goggles vs. 1.00 for Remote; Mann Whitney U test, p < .001). As expected, this difference came mainly from leftward head impulses for Goggles. with medians of .90 for leftward impulses and .97 for rightward impulses while the values for remote were .99 and 1.00 (Mann-Whitney U test, p < .001). Recall that the monocular Goggles recordings gave gains for abduction for leftward impulses and adduction for rightward impulses, while binocular Remote measurements averaged adduction and abduction responses for both leftward and rightward impulses.

Dispersions were also significantly different between the two systems, but in opposite directions for the two impulse directions. For leftward impulses, dispersion was similar for Goggles and Remote (IQRs of .08 and .075; Siegel–Tukey, p = .001), whereas for rightward impulses, and unlike the simultaneous recording result, dispersion was greater for Remote than Goggles (IQRs of .095 and .070; respectively; Siegel–Tukey, p = .005). In summary, Goggles showed lower VOR gains specifically for leftward head impulses, while Remote gave similar results for both directions.

## DISCUSSION

The main findings of this study are:

1. In simultaneous recordings in healthy subjects with Goggle-based and Remote camera vHIT systems, gain values of VOR triggered by the same lateral head impulses are significantly correlated and both yielded stable VOR gain traces, in contrast with a previous report.
2. Both systems failed to reject some traces with artifacts. Traces with unrejected artifacts increased the dispersion of distributions of VOR gains, and many of these had low VOR gains, particularly for Remote in the simultaneous, but not the control protocol. The Goggles interpolation algorithm compensated for artifacts, leading to gains in the normal range (perhaps fortuitously in some cases).
3. In individual simultaneous traces without artifacts, VOR gain values from Goggles were more dispersed than from Remote, suggesting lower precision. Under normal operating conditions, the distribution of VOR gains for Goggles was also greater than Remote likely (as previously reported) because of the gain asymmetry between leftward head impulses (eye abduction-triggering) and rightward head impulses (eye adduction-triggering) inducing a lower gain for eye abduction since Goggles employs monocular detection of eye movements.
4. The Remote system reports lower peak head and eye velocities than Goggles for the same head impulses, but these resulted in gains in the normal range.

### Similar results from the two systems in simultaneous recordings for same head impulse

The simultaneous recording protocol yielded VOR gain measurements from the two systems that were correlated and mostly in the normal range. These results fail to replicate the unreliable and unstable results with Remote found by van Dooren et al. (2020). We hypothesize that the noisy recordings and inaccurate gain calculations reported for Remote by van Dooren et al. (2020) may have been due to their post-processing of these data: they resampled the data at a different rate and then took the derivatives of the resulting traces. Consistent with the present results, Janky et al. (2017, 2024b) found no noisy traces with Remote, and similar gains from Remote and Goggles, albeit with data from different head impulses in 17 normal subjects and 10 patients with vestibular pathology.

### Greater dispersion and lower gains in Goggles compared to Remote

Recall that during binocular recordings, Remote calculates a mean gain between conjugated movements of the two eyes, one in adduction and the other in abduction (Murnane 2014), while monocular Goggles measures only abduction responses for leftward head impulses and only adduction responses for rightward impulses. The latter has been cited as an explanation of the lower gains found for Goggles (which records only the right eye) for leftward head impulses (McGarvie et al. 2015; Striteska et al. 2023). For the monocular Goggles system, the VOR gain asymmetry is calculated between adduction and abduction of the same recorded eye for rightward and leftward head impulses and therefore it expresses the difference between adduction and abduction (Striteska et al. 2023). Thus, the VOR gain asymmetry in Goggles could reach pathological values in cases of disorders in conjugate eye movements. (Takahashi et al. 2019; Striteska et al. 2023).

The dispersions of the distributions of VOR gains with Goggles are greater than those obtained with Remote for adduction responses in the artifact-free data and in the pooled data set. Perhaps to compensate for possible effects of dispersion on gain calculations, all commercialized vHIT systems provide guidance to the clinician about the number of head impulses required to perform to provide reliable results (i.e., typically to reach an acceptable low standard deviation (SD) of the gains for individual unrejected traces). Remote requires averaging of at least 5 head impulses per semicircular canal (SCC) tested to achieve a SD inferior to .05. In contrast, the Goggles system requires averaging traces from at least 12 head impulses for each canal. These differences make the Remote vHIT system tests less time-consuming and less onerous for the subject and clinician, and therefore more suitable for certain populations, particularly children, fragile and elderly people as well as certain neurological and psychiatric patients.

### Effect of artifacts unrejected by both systems on VOR gain results

The simultaneous recording protocol led to many more artifacts than under normal operating conditions. The simultaneous protocol may be considered to be a model for difficult recording conditions, and these artifacts are thus of clinical interest. Both systems were fairly, but not completely effective in detecting and excluding artifacts automatically from the single traces. The incidence of undetected artifacts was higher for Goggles than Remote, but more artifacts had low gains in Remote than Goggles. This is likely related to the Remote algorithm using truncated samples of the response curves (e.g. Figures 2E and G) that could exclude the peak velocity. In contrast, the Goggles algorithm compensates for artifacts (e.g. Figures 2 B, C, D, G) (by integrating the artifacts in the area under the eye velocity curve as observed by McGarvie et al. 2015). However, this could lead to inaccurate gain estimates, which would be a possible factor to contributing to the dispersion of gains observed for Goggles. It remains to be determined whether such interpolation indeed produces values which are completely accurate (particularly in responses with artifacts where the traces fluctuate erratically; e.g., Figures 2 C and G).

The two systems’ respective algorithms could give erroneous gains by failing to reject artifacts and including them in the gain calculation. While we focus here on low gains, inaccurate gain calculations in patients with pathology could give lead to erroneously normal gains, i.e., overestimation of gain in a patient with a vestibular deficit. Such inaccurate calculations could also be partly responsible for deviations for the scattering of the points in the scatterplots at the bottom of Figure 3.

More than half of the low gains in the simultaneous recordings (that represented 9.5% of the 633 head impulses) were due to artifacts that were not rejected by the respective algorithms of the two systems (33 for Remote and 4 for Goggles). The high incidence of low gains observed when using the simultaneous protocol with Remote did not occur under normal binocular conditions (reported below). Both systems could fail to detect and correct for artifacts (e.g., from brief change of gaze direction, brief lapse of the subject’s concentration on the target) while some other artifacts occurred in only one system on a given head impulse (Mantokoudis et al. 2016; Suh et al. 2017).

Thus, each system’s algorithms have limitations in detection of artifacts and calculation of the VOR gain for single traces but they only rarely affected the detection of normal responses in our subjects wheb data are averaged for each canal and within individual subjects (see Table 1). However, these issues could lead to erroneous diagnoses in patients with mean VOR gains with borderline pathological values.

At the end of vHIT recording sessions, particularly those under difficult conditions, we recommend, before averaging single traces, to examine the validated data, and search for single responses with outlier gains with respect to the other measurements made for the same semicircular canal in the subject. Such traces with no catch-up saccades regardless of the presence of artifacts, should be manually excluded from the average gain calculation.

### Lower estimates of head and eye velocity by the Remote system

In the simultaneous recordings, Remote reported substantially lower median peak head (49°/s; 21% lower) and eye (39°/s; 18% lower) velocities than Goggles, confirming Janky et al.’s (2024b) comparisons of data from different head impulses. Another study compared two goggles-based vHIT systems, Otometrics ICS Impulse® (studied here) and Interacoustic EyeSeeCam® and found that Otometrics ICS Impulse® had significantly higher median peak head velocities than Interacoustic EyeSeeCam® (+11°/s; 5% higher), again from different head impulses (van Dooren et al. 2020). Note that while the Interacoustic EyeSeeCam® system protocol requires external calibration of head and eye movements prior to each recording, ICS Otometrics ® only externally calibrates eye movements. The remote-video camera Synapsys VHIT® system does not perform external calibration but uses respective position of the eyes and pupils in relation to facial landmarks. Simultaneous recording of scleral search coil and ICS Otometrics ® (on 5 normal subjects) showed a good correlation between head velocities and VOR gain from the two systems (with high averaged correlation coefficient of .99) but did not report whether eye velocities had the same magnitudes in the two systems (MacDougall, 2009).

If the double calibration of Interacoustic EyeSeeCam® system can be considered to be the most reliable of the three video vHIT systems, then we interpret the Otometrics ICS Impulse® to slightly overestimate peak head velocities, while Synapsys-Inventis VHIT® makes underestimations. The distributions of head and eye velocities in the Remote data of Figure 4B overlap considerably, suggesting that both are underestimated by the same factor. Our observation that the gains of most Remote traces were in the normal range, and that the gains of Remote and Goggles were significantly correlated is consistent with Remote providing reliable results for VOR gain measurements, despite velocity underestimations.

### Is the Remote system functional for monocular recording?

Remote binocular recording in the normal operating mode records both eyes for each head impulse and automatically calculates the mean VOR gain between the two eyes. When one eye is not accessible for recording, Remote can operate as a monocular VHIT. Our study shows that in cases where one of the eyes cannot be recorded (strabismus, oculomotor palsy, eye prosthesis), Remote can make monocular recordings and provide VOR gain comparable to VOR gains obtained with Goggles (Figure 3B and 4A), although values for abduction were lower on average, and thresholds for determining pathology may need to be revised for this condition.

## CONCLUSIONS

Goggle-based and Remote camera vHIT systems provide similar results for simultaneous recording, provided that artifacts are appropriately excluded by software and excluding outlier VOR gain values from artifactual traces. The low values for abduction responses to leftward head impulses in Goggles suggests a revision of the clinical threshold criterion for pathological threshold values for gain and gain asymmetry with these monocular recordings. Alternatively, in cases of oculomotor disorders (central or peripheral), the binocular remote recording is preferable since the monocular recording leads to VOR asymmetries even in normal subjects. Other factors in the choice of systems are Remote’s greater comfort for patients and the lower numbers of head impulses required for Remote recordings compared to Goggles, and thus reducing the time required to carry out the test. The goggles are also difficult or impossible for certain populations to tolerate (like pediatric and neurological patients), rendering remote vHIT systems more feasible in these cases.

## Institutional Review Board Approval

This prospective study is part of the AUDIOGENAGE research program involving human participants and was approved by the Comité de Protection des Personnes Sud-Ouest et Outre-mer 1 (the French Southwest and Overseas 1 Committee for the Protection of Persons) on February 18, 2022. The study complies with the data protection authority CNIL (the French National Commission on Informatics and Liberties) reference methodology (MR-001). The ClinicalTrials.gov registration number is NCT05312983. Informed consent was obtained from all subjects for inclusion prior to study participation, which was conducted in accordance with the Declaration of Helsinki.

## Data Availability

All data produced in the present study are available upon reasonable request to the corresponding author.

## Acknowledgements

Thanks to France Maloumian for expert preparation of figures. This work was done in the framework of the AUDIOGENAGE research program supported by the French Agence National de la Recherche, Fondation pour l’Audition, and Sensorion SA.

## Author Contribution statement

SRWV, KK and GG designed and performed the experiments.

KK performed statistical computations.

KK, SRWV and SIW analyzed the data and designed the figures.

SRWV and SIW wrote the article.

HTV was responsible for project administration and funding acquisition.

All authors (KK, GG, SIW, HTV and SRWV) approved the final version of the article.

## Abbreviation list

VOR Vestibulo-ocular response

vHIT Video-head impulse test

Remote system Synapsys-Inventis®

Goggles system Otometrics ICS-Interacoustic Natus®

SCC Semi-circular canals

